# A customizable LLM-based method for generating synthetic longitudinal Dutch general practice records

**DOI:** 10.64898/2026.12.22.26370742

**Authors:** Vivian Nguyen, Yannick ter Heerdt, Reinier C.A. van Linschoten

**Affiliations:** Erasmus University Rotterdam, Rotterdam, the Netherlands; Department of General Practice, Erasmus MC, Rotterdam, the Netherlands

## Abstract

**Introduction:** Large language models (LLMs) are being developed to support general practitioners, for example by summarizing patient records. Testing such tools requires realistic patient data, but access to real records is restricted. We aimed to develop a customizable LLM-based method for generating synthetic longitudinal Dutch general practice records. We also assessed the quality of these records and their use as test data.

**Methods:** Records were generated with GPT-5.6 from a patient configuration file. The user could specify the patient characteristics, episodes, record period and number of contacts. A one-shot and a multi-agent pipeline were compared in a pilot using technical checks, an LLM-based assessment and a face validity review. The selected pipeline was used to generate ten records. These records were assessed with the LLM-based assessment and the technical checks. Finally, documentation noise was added. In a question answering benchmark, GPT-6 answered ten questions per record.

**Results:** Both pilot records received a face validity score of 5 out of 7. The one-shot pipeline was selected because of its higher LLM pass rate (72% versus 69%) and its simplicity. The ten final records covered 6 to 20 years of care, with 35 to 100 contacts per record. The final records passed 90% of the criteria in the LLM-based assessment. One of 570 technical checks failed. The records contained fewer contacts and episodes than expected from national data. GPT-6 answered 96 of 100 questions correctly.

**Conclusion:** Synthetic longitudinal Dutch general practice records can be generated with an LLM. These records can serve as test data for LLM applications, although they are still more orderly than real records and contain some errors.

## Introduction

The use of electronic health records (EHRs) has increased physicians’ administrative workload, with potential consequences for both patient care and physician well-being (1–3). Time pressure among general practitioners related to EHR was associated with greater burnout, lower job satisfaction and a stronger intention to leave their practice (4). Large language models (LLMs) have emerged as a possible way to ease the burden of clinical documentation (5). They are also being investigated for information processing, for example by summarizing longitudinal EHR data to support clinical decision-making (6). Interest in these applications is high: in a survey among UK general practitioners, 81.7% found it useful for an LLM to review a patient’s record and present a summary before a consultation (7).

However, developing and evaluating EHR summarization tools requires realistic patient data. Yet regulatory and ethical requirements restrict access to real patient data. Anonymization reduces the risk of re-identification, but previous studies have re-identified a considerable proportion of records in health data (8). This mainly occurred when the data were not anonymized according to existing standards. In addition, data scarcity and high annotation costs limit the availability of high-quality training data for AI development (9). Synthetic data offer an approach to addressing these access constraints (10). Early synthetic data generators produced structured health records without realistic free-text clinical notes (11). More recent advances in LLMs have made it possible to generate synthetic clinical text for general practice, Dutch physiotherapy and hospital settings (12–14).

Existing synthetic patient data still have several limitations. Few methods can reproduce all characteristics of longitudinal patient data, such as their temporal structure (15). Most methods also require large amounts of real training data. Synthetic data derived from real records may still disclose identifiable information (16). Synthetic data may also fail to capture the complexity of real clinical practice. In addition, robust methods to assess their quality are lacking.

These limitations are particularly challenging for general practice records, which cover many years of care and combine free text with structured data. To our knowledge, no method has been described for generating such records. To address this gap, we developed a customizable LLM-based method for generating synthetic longitudinal Dutch general practice records. In addition, we assessed the quality of the records and evaluated their use as test data for LLM applications.

## Methods

Our study consisted of four parts. First, we developed two pipelines for generating synthetic patient records (section A). Second, we developed a quality assessment framework for the synthetic records (section B). Third, we used this framework to decide on the best pipeline to generate the ten final records (section C). Fourth, we evaluated the final records as test data by asking an LLM questions about them and scoring the answers against predefined reference answers (section D).

### A. Synthetic patient record generation

#### Reference database and record review

We used the Rijnmond Gezond database from the General Practice Department of the Erasmus Medical Centre as a reference source for the structure and language of Dutch general practice documentation (17). This database contains pseudonymized patient data from participating general practices in the southwestern Netherlands. It includes diagnoses coded using the International Classification of Primary Care (ICPC), free-text SOAP (Subjective, Objective, Assessment and Plan) notes, prescriptions, laboratory results, referral and outpatient clinic letters.

A data analyst selected 100 patient records for review at random, each containing at least 5 letters, 20 registered episodes and 100 consultation notes. The author reviewed the selected records manually within the secure research environment to identify general documentation characteristics, focusing on record structure and language. The database was used only as a source of inspiration. No patient information from the Rijnmond Gezond database was copied into the synthetic records or entered into an LLM.

#### Patient configuration

A patient configuration file was created in Excel to define the input for each fictional patient. Each fictional patient was designed around a clinical theme, such as pregnancy or a frail older adult. The author selected all episodes to fit this theme and specified them in the patient configuration file. The required patient settings were a fictional patient identifier, sex, age, record duration in years, the total number of clinical contacts and at least one episode name. The total number of contacts was based on an average of about five per year. This was in line with the average of 5.4 contacts per year for patients in contact with their general practice in the Netherlands (18). The model distributed these contacts over the record period and the episodes, so that the number of contacts could vary between years, for example with more contacts during periods of illness. Episodes could also optionally be specified with a description and a number of contacts per episode. Optional patient background characteristics included smoking, alcohol use, family history, living situation and profession.

Allergies, microbiological results and laboratory results each had a separate generation-mode setting: automatic or manual. In automatic mode, the component was generated by the LLM. In manual mode, the component was based on information entered manually in the patient configuration file. The patient configuration file contained no separate generation modes for prescriptions, vital signs or correspondence. These components were generated based on the fictional patient’s clinical course.

#### Synthetic data generation

Each synthetic record represented one fictional patient over a defined period. All clinical text was written in Dutch. Each record consisted of the following data:

• **Patient background information,** including smoking, alcohol use, family medical history, living situation and profession;

• **Episode lists**, including ICPC codes, start dates, end dates (if applicable) and episode status (active or closed);

• **Consultation notes,** following the SOAP structure and written in telegram style, reflecting common Dutch general practice documentation. Each note also contained a date, contact identifier, healthcare professional, contact type and linked episode;

• **Correspondence**, including referral letters, outpatient clinic letters, emergency department letters and discharge letters.

• **Prescription overview,** including the prescription name, indication, dosage, start and end dates and status (active, one-time or discontinued);

• **Allergy information,** including the allergen, type of allergy, reaction, severity, registration date and status;

• **Microbiological results**, including the sampling and result dates, linked episode, material, requested tests, result, pathogen with colony count, conclusion and for positive cultures, an antibiogram.

• **Laboratory results**, including the date, linked episode, test, value, unit, reference value and abnormality flag. Reference values were based on the Dutch College of General Practitioners’ Laboratory Diagnostics guideline (LESA) (19);

• **Vital signs,** including the date, contact identifier, linked episode, parameter (e.g. blood pressure, heart rate, body weight), value and unit. Each entry corresponded to a measurement documented in the objective section of a consultation note.

The data generation procedure was implemented in Python 3.14 and used GPT-5.6 through the OpenAI application programming interface (API). The full code is openly available on GitHub (see data availability). Two record generation pipelines were implemented: a one-shot generation pipeline and a multi-agent generation pipeline. The one-shot pipeline requested a complete record in a single model request. In the multi-agent pipeline, generation was divided across six consecutive agents with task-specific instructions: (1) a clinical blueprint, (2) a contact plan, (3) the consultation notes, (4) laboratory, microbiological results and vital signs, (5) prescriptions and allergy information and (6) correspondence. See Figure 1 for a schematic overview of the two pipelines. A detailed description can be found in Supplementary File 1.

**Figure 1.**
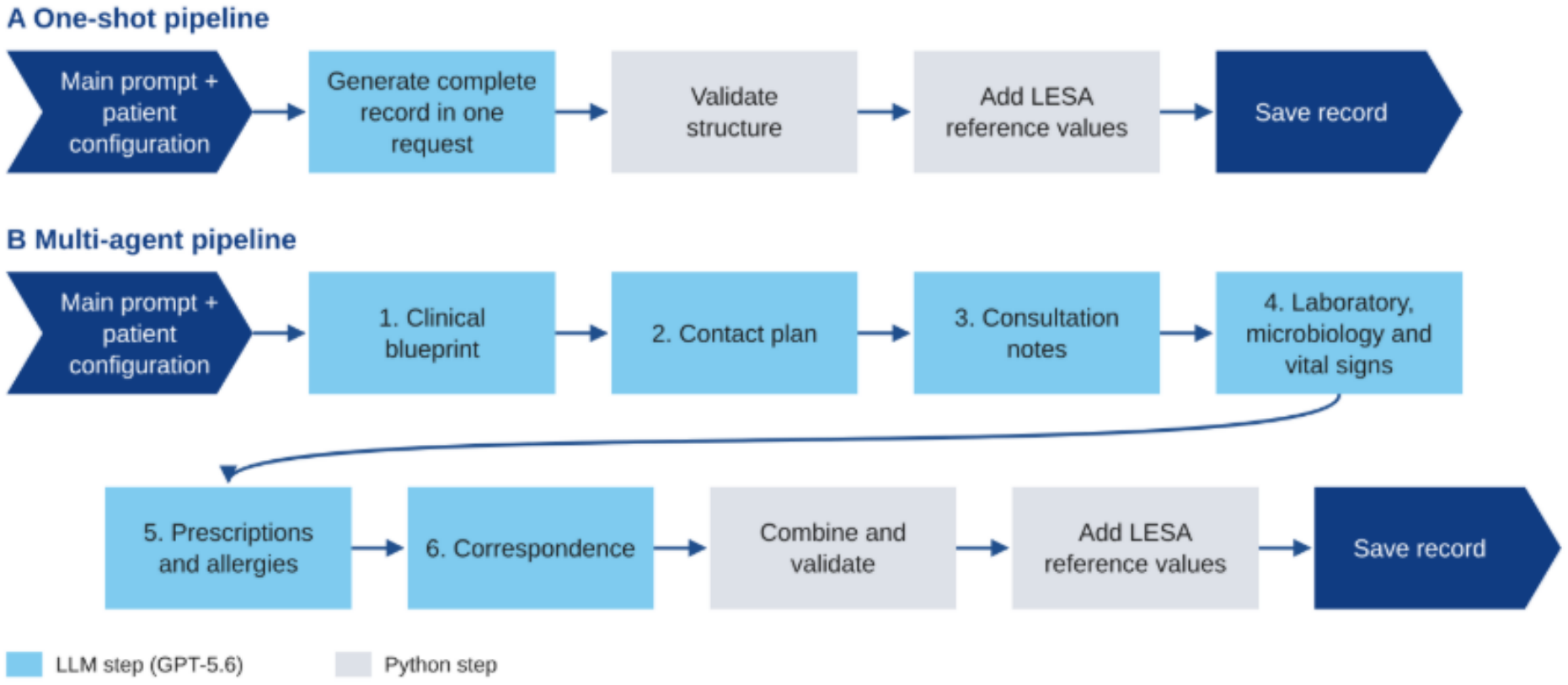
Schematic overview of the two record generation pipelines. (A) The one-shot pipeline (B) The multi-agent pipeline. In both pipelines, Python added the LESA reference values to the laboratory results.

Each pipeline used two prompts: a main prompt and a patient-specific prompt. In the pilot, both pipelines used the same prompts. The main prompt remained the same for all fictional patients. It instructed the model to generate fictional patient information, to write all clinical text in Dutch and to use the SOAP format for consultation notes. It also required prescriptions, correspondence and test results to be consistent with the clinical information in the consultation notes. The patient-specific prompt was built from the patient configuration file and contained the settings for the individual patient. In the multi-agent pipeline, each agent additionally received task-specific instructions and the output of the preceding agents.

The structured model output was defined using Pydantic models. These models specified the field names, data types, permitted values and required fields for each record component. The complete Pydantic definitions are provided in Supplementary File 2. Each record was exported to an Excel workbook. The workbook contained three worksheets: “Patiëntgegevens” contained patient demographic and background information; “Episodelijst” contained the episode overview; “Journaal” contained consultation notes and separate tables for prescriptions, correspondence, allergies, microbiological results, laboratory results and vital signs.

#### Documentation noise

A separate post-processing module was used to add documentation noise to the clean baseline record. Its purpose was to make the record more realistic by varying the documentation style while leaving the clinical content unchanged. Only the free text of the SOAP sections was modified. Correspondence letters were left unchanged.

Four types of documentation noise were distinguished: spelling errors, abbreviations, punctuation errors and clinical shorthand (e.g. “fever-” for absent fever). A probability between 0 and 1 was specified for each noise type in an Excel settings file. The same probabilities were applied to all ten records. For every eligible section, Python independently drew for each noise type whether it was selected. It used the specified probabilities and a fixed random seed to ensure reproducibility. A SOAP section was eligible for noise if it contained text.

Sections selected for one or more noise types were rewritten by GPT-5.6 through the OpenAI API. The model was instructed to apply only the selected noise types, using predefined descriptions and examples. A selected noise type was only applied when it was appropriate for the text. The section remained unchanged if a noise type was not applicable. For example, clinical shorthand could not be applied to a note that did not contain a list of absent symptoms. All changes were recorded in a noise log (GitHub).

### B. Quality assessment framework

Record quality was assessed at three levels: technical checks, an LLM-based assessment and a human face validity review. The full checklist criteria are available in the project’s GitHub repository (see Data availability).

#### Technical checks

A Python script compared each exported record with its corresponding patient configuration. Checks covered contact counts, episode associations, dates, required fields, manually specified entries, laboratory units and reference values and generation artefacts in the free text. Each criterion was classified as pass, fail or missing. Missing was assigned when a criterion was not applicable to the record or could not be evaluated using the available record fields. These two situations were not distinguished.

#### LLM-as-a-judge

A separate LLM-based assessment was performed with a Python script using GPT-5.6. The model received the complete record and the predefined assessment criteria. These focused on consistency between consultation notes and between the notes and the prescription list, test results and correspondence. Some criteria were based on the clinical guidelines of the Dutch College of General Practitioners (Nederlands Huisartsen Genootschap, NHG), which are the standard of care in Dutch general practice (20). For these criteria, the model could consult the relevant guideline through a web search restricted to richtlijnen.nhg.org. Each criterion was classified as pass, fail or missing, with a short explanation. As in the technical checks, missing was assigned when a criterion was not applicable or could not be evaluated, without distinguishing between these situations.

#### Human review

The human review focused on face validity. One general practitioner in training assessed whether each record appeared to be a realistic Dutch general practice record. The records were presented with documentation noise and in random order. The reviewer was blinded to the generation pipeline. The reviewer rated each record on a scale from 1 (clearly not a real record) to 7 (indistinguishable from a real record) and described in a few sentences what stood out.

### C. Pipeline selection and generation of the final records

Figure 2 shows how we applied the quality assessment framework to the generation pipelines. A pilot record was generated with both pipelines from the same patient configuration and assessed using the same technical checks and LLM-based assessment.

**Figure 2.**
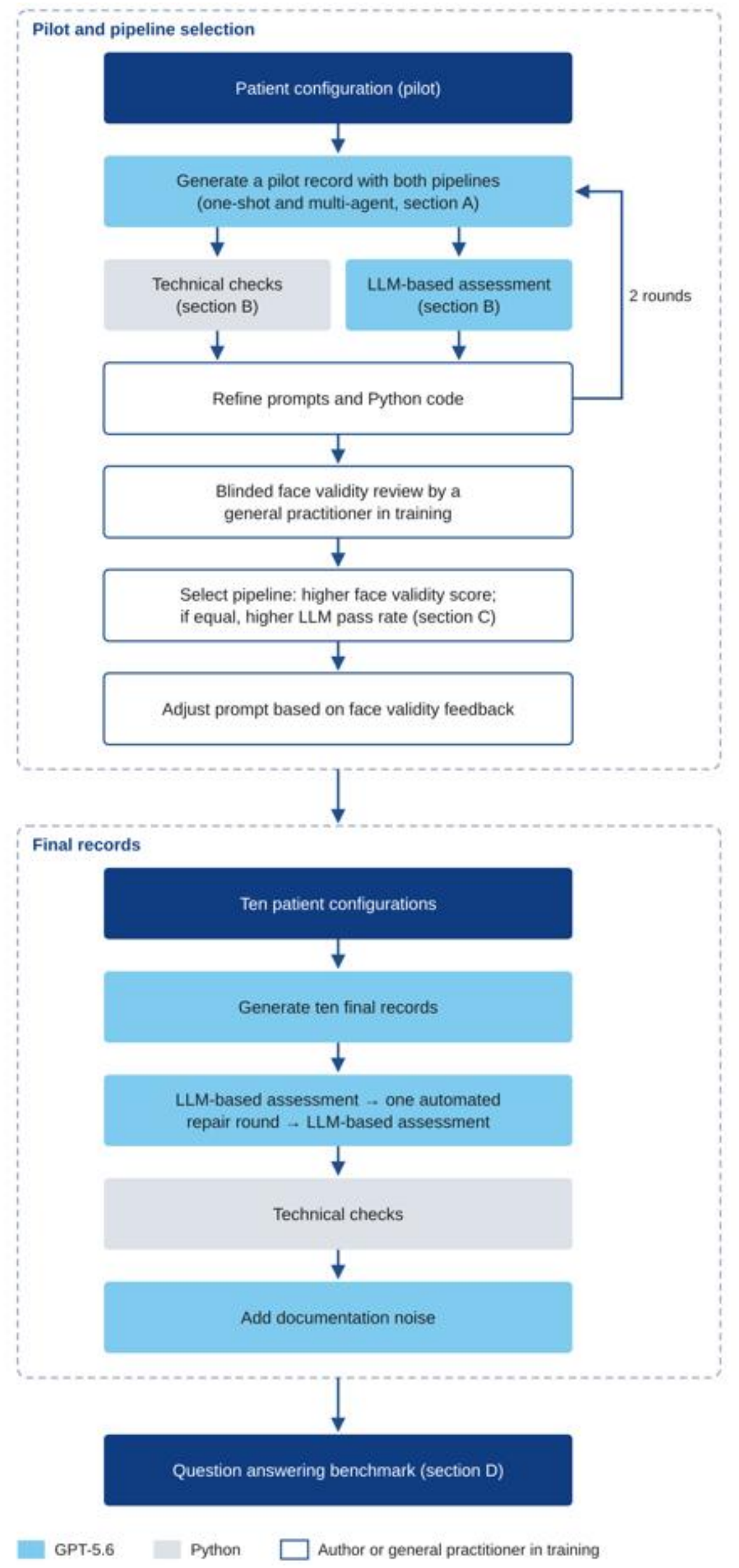
Overview of the study procedure. Both pipelines were refined and compared in a pilot. The selected pipeline was used to generate ten final records.

Based on these results, the prompts and Python code of both pipelines were refined. This process was performed in two rounds. The resulting records of both pipelines, with documentation noise, were then assessed for face validity by human review. The pipeline whose record received the higher face validity score was selected. If both records received the same score, the pipeline with the higher proportion of pass ratings in the LLM-based assessment was selected. Before generating the final records, the prompt of the selected pipeline was further adjusted based on feedback from the face validity review.

The selected pipeline was then used to generate ten final records. Each final record was assessed with the LLM-based assessment and then refined in one automated repair round. The record and the criteria classified as fail were sent to the model, which returned targeted changes, after which the refined record was assessed again. Criteria that still failed after the repair round were accepted and not corrected further.

The technical checks were then applied to the final version of each record. The criteria that failed were also accepted. Finally, documentation noise was added to each record. All changes are available on GitHub (see data availability).

### D. Question answering on synthetic records

To assess whether the synthetic records are suitable as test data for LLM applications, we evaluated how accurately an LLM answered questions about the final records with documentation noise. For each record, ten questions were formulated. Most questions were based on the noise log and targeted information affected by noise. For example, when a symptom in a consultation note contained a spelling error, the question asked which symptom the patient reported at that consultation. The remaining questions concerned other content, such as allergies, prescriptions, laboratory results, vital signs, microbiology and letters from medical specialists. A reference answer was predefined for each question. The complete record and the ten questions were presented to GPT-6 using a fixed prompt, with a new session for each record. The author scored each answer against the reference answer as correct (1) or incorrect (0).

## Results

### Quality assessment and pipeline selection

Table 1 shows the results of the final pilot round. In the technical checks, both records failed the same criterion. Some contacts were dated before the start date of the linked episode (criterion 12). In the LLM-based assessment, both records failed several of the same criteria. Several failures concerned type 2 diabetes. Metformin was started instead of an SGLT2 inhibitor in a patient with a very high cardiovascular risk (L19) and check-ups were not performed at the recommended frequency (L20).

**Table 1.** Quality assessment of the final pilot records.

|  | **One-shot** | **Multi-agent** |
|---|---|---|
| Technical checks, pass / fail / missing (n) | 50/1/6 | 52/1/ 4 |
| LLM-based assessment, pass / fail / missing (n) | 36/14/0 | 33/15/2 |
| LLM-based assessment, pass rate (%) | 72 | 69 |
| Face validity score (1–7) | 5 | 5 |
| Generation time (min) | 14 | 8 |

The remaining failed criteria differed between the records. In the one-shot record, some of these concerned inconsistencies between the medication list and the notes (L23, L24). In the multi-agent record, some concerned clinical decisions that did not follow the NHG guidelines, for example a diabetes diagnosis based on a single fasting glucose (L16).

The general practitioner in training rated the face validity of both records as 5 out of 7. He noted that real general practice records are less complete and less structured. The synthetic records were more orderly and contained few minor conditions, which made them less realistic. As both records received the same face validity score, we selected the one-shot pipeline based on its higher LLM pass rate (72% versus 69%) and its simplicity.

### Description of the ten synthetic records

Table 2 summarizes the characteristics of the ten final records. The records represented five women and five men aged 19 to 88 years at the end of the record period. Record periods ranged from 6 to 20 years and the number of contacts ranged from 35 to 100. Each record contained 7 to 11 episodes. Each record was built around a clinical theme, such as pregnancy or a frail older adult. Allergy or laboratory data were entered manually in the patient configuration for three records. For the other records, these components were generated automatically. All patient configurations and the ten synthetic records are available on GitHub (see data availability).

**Table 2.** Characteristics of the ten synthetic records.

| **Record** | **Sex** | **Age (years)** | **Period (years)** | **Contacts** | **Theme** | **Episodes** | **Manual input** |
|---|---|---|---|---|---|---|---|
| **P01** | F | 34 | 6 | 35 | Pregnancy and mental health | Migraine, anxiety disorder, pregnancy, gestational diabetes, mastitis, postpartum depression, acute upper respiratory tract infection, low back pain, cystitis | - |
| **P02** | M | 58 | 15 | 75 | Alcohol and liver disease | Hypertension, gastro-esophageal reflux disease, gout, warts, alcohol abuse, depression, acute pancreatitis, cerumen impaction, liver cirrhosis | - |
| **P03** | F | 76 | 20 | 100 | Oncology and treatment side effects | Osteoporosis, seborrheic dermatitis, breast cancer, lymphoedema, atrial fibrillation, dyspepsia, vertebral fracture | Allergy |
| **P04** | M | 45 | 10 | 50 | Severe mental illness with somatic consequences | Schizophrenia, drug abuse, acute upper respiratory tract infection, tinea pedis, obesity, constipation, type 2 diabetes mellitus, hypercholesterolemia, cellulitis | Laboratory |
| **P05** | F | 52 | 12 | 60 | Autoimmune disease and immunosuppression | Iron deficiency anemia, shoulder complaints, coeliac disease, rheumatoid arthritis, carpal tunnel syndrome, menopausal symptoms, herpes zoster, pneumonia, hypertension | - |
| **P06** | M | 67 | 18 | 90 | COPD and palliative care | Hypertension, COPD, knee complaints, fatigue/weakness, benign prostatic hyperplasia, COPD exacerbation, hordeolum, lung cancer, pain, acute upper respiratory tract infection, palliative care | - |
| **P07** | F | 88 | 8 | 40 | Frail older adult | Heart failure, chronic kidney disease, Alzheimer’s disease, vaginal candidiasis, recurrent urinary tract infections, delirium, falls | - |
| **P08** | M | 19 | 12 | 60 | From childhood to adolescence | Eczema, acute otitis media, peanut allergy, asthma, ADHD, ankle sprain, hand laceration, infectious mononucleosis, acne, soft drug abuse/dependence | Allergy |
| **P09** | F | 41 | 9 | 45 | Gynecology, chronic pain and psychosocial problems | Chlamydia infection, acute upper respiratory tract infection, irritable bowel syndrome, endometriosis, subfertility, headache, miscarriage, Graves’ disease, stress-related symptoms, chronic pelvic pain | - |
| **P10** | M | 72 | 20 | 100 | Type 1 diabetes with complications | Type 1 diabetes mellitus, hypertension, warts, diabetic retinopathy, erectile dysfunction, myocardial infarction, severe hypoglycemia, shoulder pain, peripheral arterial disease, diabetic foot ulcer, chronic kidney disease | - |

### Descriptive statistics

Table 3 presents the content of the ten final records. The records differed in size and content, depending on the clinical theme and the length of the record period. Most contacts were practice consultations with the general practitioner. The practice nurse for somatic care was involved in records with chronic conditions. The practice nurse for mental health and the doctor’s assistant appeared in only a few records.

**Table 3.** Content of the ten final records.

|  | **P01** | **P02** | **P03** | **P04** | **P05** | **P06** | **P07** | **P08** | **P09** | **P10** | **Total** |
|---|---|---|---|---|---|---|---|---|---|---|---|
| **Contacts** | 35 | 75 | 100 | 50 | 60 | 90 | 40 | 60 | 45 | 100 | 655 |
| *Contact type* |  |  |  |  |  |  |  |  |  |  |  |
| Practice consultation | 25 | 49 | 75 | 33 | 35 | 52 | 15 | 53 | 24 | 55 | 416 |
| Telephone contact | 5 | 5 | 6 | 4 | 9 | 18 | 9 | 3 | 9 | 5 | 73 |
| Home visit | 0 | 0 | 0 | 0 | 0 | 10 | 8 | 0 | 0 | 1 | 19 |
| Administrative contact | 5 | 21 | 19 | 13 | 16 | 10 | 8 | 4 | 12 | 39 | 147 |
| of which letter processing | 2 | 10 | 5 | 5 | 6 | 3 | 2 | 3 | 7 | 30 | 73 |
| *Healthcare professional* |  |  |  |  |  |  |  |  |  |  |  |
| General practitioner | 29 | 59 | 89 | 31 | 50 | 59 | 40 | 47 | 40 | 74 | 518 |
| Practice nurse, somatic care | 0 | 15 | 11 | 19 | 10 | 31 | 0 | 8 | 0 | 23 | 117 |
| Practice nurse, mental health | 5 | 0 | 0 | 0 | 0 | 0 | 0 | 0 | 5 | 0 | 10 |
| Doctor’s assistant | 1 | 1 | 0 | 0 | 0 | 0 | 0 | 5 | 0 | 3 | 10 |
| **Episodes** | 9 | 9 | 7 | 9 | 9 | 11 | 7 | 10 | 10 | 11 | 92 |
| **Letters** | 2 | 13 | 7 | 10 | 8 | 4 | 4 | 5 | 10 | 35 | 98 |
| Referral letter | 0 | 3 | 2 | 0 | 2 | 1 | 2 | 2 | 3 | 3 | 18 |
| Outpatient clinic letter | 2 | 8 | 5 | 10 | 6 | 3 | 2 | 2 | 7 | 30 | 75 |
| Emergency department letter | 0 | 1 | 0 | 0 | 0 | 0 | 0 | 1 | 0 | 1 | 3 |
| Discharge letter | 0 | 1 | 0 | 0 | 0 | 0 | 0 | 0 | 0 | 1 | 2 |
| **Laboratory results** | 4 | 135 | 58 | 85 | 96 | 43 | 41 | 7 | 18 | 54 | 541 |
| **Microbiological results** | 1 | 0 | 0 | 0 | 0 | 0 | 4 | 0 | 1 | 0 | 6 |
| **Prescription entries** | 11 | 14 | 12 | 7 | 16 | 29 | 9 | 9 | 12 | 37 | 156 |
| Active / stopped / one-off | 2 / 8 / 1 | 3 / 9 / 2 | 6 / 5 / 1 | 4 / 3 / 0 | 4 / 10 / 2 | 6 / 19 / 4 | 2 / 3 / 4 | 4 / 5 / 0 | 3 / 8 / 1 | 9 / 26 / 2 | 43 / 96 / 17 |
| **Allergies** | 0 | 0 | 1 | 0 | 0 | 0 | 0 | 1 | 0 | 0 | 2 |
| **Vital sign measurements** | 10 | 90 | 94 | 69 | 68 | 144 | 39 | 66 | 20 | 101 | 701 |

To place these numbers in context, we compared them with national data from Dutch general practice in 2025 (18). The expected numbers were calculated as the national average per person per year multiplied by the total period of our records (130 years). Based on these data, 701 contacts would be expected in total. Our records contained 655 contacts, of which 147 were administrative contacts. Administrative contacts are not included in the national figures. The records contained 92 episodes in total, while 354 acute episodes alone would be expected. They contained 18 referral letters, compared with 41 expected. Home visits were more frequent than expected (19 versus 13). The practice nurse for somatic care had more contacts than expected (117 versus 68), based on an estimate from chronic disease management programmes. The general practitioner (518 versus 584) and the practice nurse for mental health (10 versus 24) had fewer contacts than expected.

The distribution of documentation noise, the note length and the number of tokens per record are provided in Supplementary File 3.

### Quality of the final ten records

Table 4 shows the results of the LLM-based assessment before and after the automated repair round. The table also shows the results of the technical checks per record. Before repair, three criteria failed most often in the LLM-based assessment. The content of the O section failed in 10 records (L9). The timing of follow-up in the P section failed in 8 records (L12). The follow-up of chronic conditions failed in 7 records (L20). The repair round reduced the number of fails from 75 to 42, although it also introduced 21 new fails. Fails in the O section were resolved in 9 of the 10 records. The timing of follow-up still failed in 7 of the 8 records. The follow-up of chronic conditions failed in more records after repair than before (9 versus 7). The results per criterion are available on GitHub (see data availability).

**Table 4.** Results of the LLM-based assessment before and after automated repair and the technical checks of the final records.

| **Record** | **LLM pass<br>before** | **Fails<br>before** | **Changes** | **LLM pass<br>after** | **Fails<br>after** | **Technical checks<br>Pass / Fail / Missing** |
|---|---|---|---|---|---|---|
| P01 | 92%<br>(36/39) | 3 | 9 | 95%<br>(38/40) | 2 | 47 / 0 / 10 |
| P02 | 85%<br>(35/41) | 6 | 69 | 90%<br>(38/42) | 4 | 38 / 0 / 19 |
| P03 | 86%<br>(37/43) | 6 | 12 | 88%<br>(38/43) | 5 | 41 / 0 / 16 |
| P04 | 81%<br>(29/36) | 7 | 30 | 86%<br>(30/35) | 5 | 38 / 0 / 19 |
| P05 | 71%<br>(29/41) | 12 | 34 | 92%<br>(36/39) | 3 | 35 / 0 / 22 |
| P06 | 83%<br>(33/40) | 7 | 55 | 85%<br>(34/40) | 6 | 39 / 1 / 17 |
| P07 | 80%<br>(35/44) | 9 | 27 | 93%<br>(42/45) | 3 | 48 / 0 / 9 |
| P08 | 81%<br>(35/43) | 8 | 35 | 91%<br>(39/43) | 4 | 37 / 0 / 20 |
| P09 | 90%<br>(35/39) | 4 | 13 | 95%<br>(40/42) | 2 | 41 / 0 / 16 |
| P10 | 69%<br>(29/42) | 13 | 146 | 81%<br>(35/43) | 8 | 40 / 0 / 17 |
| **Total** | **82%<br>(333/408)** | **75** | **430** | **90%<br>(370/412)** | **42** | **404 / 1 / 165** |

A few examples of fails are:

### P06 (timing of follow-up)

*Note:* “General practitioner will discuss the results at the follow-up visit.” *Problem*: “For several planned follow-up contacts, it is missing when they take place: C002 (13-11-2008: discuss results ‘at the check-up’). […] The care provider is usually named, but the time frame is missing.”

### P09 (follow-up of chronic conditions, after repair)

*Note:* “Policy: Reduce thiamazole to 5 mg once daily. Thyroid function every 3 months via the outpatient clinic. Outpatient follow-up in 1 year.” *Problem*: “C030, 10-03-2023 to C044, 18-05-2026: during continued use of thiamazole 5 mg, more than three years of documented thyroid function monitoring are missing. In C030, thyroid function every 3 months via the outpatient clinic and an outpatient check-up after 1 year were explicitly agreed. The next recorded values and specialist check-up date from 14-05-2026. No explanation is given for the missing checks.”

In the technical checks, one criterion failed in one record (P06). A laboratory reference value for creatinine did not match the LESA reference table for the patient’s age. This error was accepted. The results of all checks are available on GitHub (see data availability).

### Benchmark: question answering

The ten synthetic records with documentation noise were used to answer 100 questions. GPT-6 answered 96 of the 100 questions correctly (96%). Seven records scored 100%, two records scored 90% (P01 and P02) and one record scored 80% (P03).

83 out of 85 (98%) questions based on the noise log were answered correctly. 13 out of 15 (87%) questions on other content were answered correctly. These concerned microbiology, allergies, medication, laboratory results, vital signs and correspondence.

In all four incorrect answers, the model answered “missing” while the information was present in the record. All questions, reference answers, model answers and scores are available on Github.

## Discussion

### Main findings

We developed a one-shot and a multi-agent pipeline for generating synthetic longitudinal Dutch general practice records. We also developed a quality assessment framework to evaluate the records. Using this framework, we compared the two pipelines in a pilot. Both pipelines received the same face validity score. We then selected the one-shot pipeline because of its higher LLM pass rate and simplicity. With this pipeline, we generated ten synthetic records. To assess their use as test data, we created a question answering benchmark of 100 questions about the records. GPT-6 answered 96 of them correctly.

### Comparison with previous work

We contributed to the existing literature in three ways: the type of records, the generation method and the quality assessment. First, we generated a different type of record. Synthetic patient records have been generated before, but mostly as structured data, single notes or records of hospital care. One study developed a simulator that generated patients over their lifetime (11). It produced structured data without detailed clinical notes. Other studies used LLMs to generate Australian general practice notes or primary care encounters for respiratory diseases (14,21). Each described a single consultation. Fewer studies have generated longitudinal records with clinical notes (12,22). One of these studies focused on hospital admissions (12). In the Netherlands, synthetic physiotherapy records have been generated with several sessions within one treatment episode (13). None of these records covered multiple years of general practice care across multiple episodes. Our records covered up to 20 years of care. They combined free-text notes and letters with structured data, such as prescriptions and laboratory results.

Second, we used a different generation method. Previous studies used different approaches to generate records. Two studies used multi-stage or multi-agent pipelines (12,22). One of these studies found that adding all details to a hospital journey in a single LLM call reduced quality (12). We compared a one-shot and a multi-agent pipeline. In our pilot, the multi-agent pipeline did not perform better than the one-shot pipeline. The source of the clinical content also differed between studies. One study based its records on real de-identified structured data (22). This requires access to real patient data. Another study based its records on public medical education material (23). Every diagnosis and finding in the records could be traced back to this material. As a result, the content of each record was known in advance. Our method combined human input with LLM generation. The user set part of the content in the patient configuration file, including the episodes, the period of care and the number of contacts. The LLM then generated the rest of the record. This required no real patient data. It also made the method customizable. Records can be generated for specific patient groups or conditions. The amount of documentation noise can also be adjusted.

Third, we evaluated the records in a different way. Previous studies used comparison with population statistics, review by physicians, LLM-based validators or a blinded test of whether physicians could distinguish synthetic from real records (12,14,21–24). Most studies used one or two of these methods. We evaluated the records in four ways. Technical checks tested the structure of the records without an LLM. The LLM-based assessment focused on consistency and clinical content. Part of its criteria was based on national guidelines. A general practitioner in training rated face validity. Finally, a question answering benchmark tested the records in their intended use, as test data. Our evaluation therefore covered more aspects than most previous studies. However, our face validity review was more limited. It included one reviewer and no real records for comparison.

### Usefulness as test data

LLMs are being tested for tasks such as summarizing patient records and answering questions about them. For hospital documents, LLM-generated summaries were rated as equivalent or superior to those of medical experts (25). For simulated primary care records, clinicians rated LLM-generated summaries slightly lower overall (26). However, these summaries had similar accuracy and omitted less important information than those written by clinicians. In question answering, the best models answered 84% to 97% of questions about patient records correctly (27,28). Still, LLMs made errors. The best model missed about half of the clinically relevant findings when summarizing a record (23). In question answering, performance decreased in longer records and in records with multiple notes (28). All models struggled to recognize missing information (27). Refining prompts and workflows reduced such errors (29).

These errors indicate that AI tools for patient records need careful evaluation. This is increasingly relevant, as the use of AI-supported applications in Dutch general practice is growing. Almost half of general practices used such applications in 2025, compared with one in five in 2024 (30). Tools that summarize general practice records are currently also being developed and validated in the Netherlands (31).

Our synthetic records could contribute to such evaluations. They contain no real patient data, which makes the validation of LLM tools easier. To our knowledge, they are the first synthetic longitudinal records of Dutch general practice.

There is no consensus on how the usefulness of synthetic health data should be assessed. A review of 73 studies found 17 methods to assess utility, without agreement on which method was optimal in which situation (32). Another study concluded that synthetic data should be assessed in the context of their use (33). Our records were intended as test data for LLMs. Based on this purpose and on findings from previous studies, we formulated four requirements for synthetic records (10,27,28,34,35).

First, the synthetic records should resemble real care, including its imperfections. Small changes in text, such as typos, reduced the clinical accuracy of LLMs (35). Test data without such imperfections may therefore overestimate LLM performance. Our records contained documentation noise. Deviations from guidelines also occur in real care. In Dutch general practice, antibiotic prescribing followed the guidelines for most conditions. For some conditions, such as acute otitis media, prescribing potentially deviated from the guidelines in about a third of patients (34). Our records deviated from guidelines in several places, although these deviations were unintended.

Second, the synthetic records should cover a range of patients and conditions, as LLM tools in general practice can be used for any patient in a practice. Our records varied in age, sex and clinical theme. Ten records cannot cover the full range of general practice. The patient configuration allows more records to be generated for other patient groups.

Third, the synthetic records should be long and include missing information. LLM performance decreased in longer records (28). With 10,192 to 30,985 tokens per record, our records were longer than the records in existing question answering benchmarks (27,28). A complete record still fits within the context window of current LLMs (36). The records may therefore be suitable for applications that need the whole record, such as summarization before a consultation. Real records of older patients may exceed the context window. Our method can generate such longer records by increasing the number of contacts. LLMs also struggled to recognize missing information (27). Missing information was not deliberately included in our records or tested in the benchmark.

Finally, the synthetic records should be openly available, so that different tools can be compared on the same records. A review identified the public release of datasets as one of the use cases of synthetic data in health care (10). Our records and code are openly available.

The records could also be used to test other applications. One example is the extraction of information from letters. GPT-4 has been used to extract diagnoses, medication and allergies from discharge letters of 20 patients in German hospitals (37). Our records contain incoming correspondence in Dutch, which allows such tools to be tested in Dutch general practice. Another example is the handling of rare conditions. These conditions appear infrequently in the population of a single practice (14). Deliberately generating such cases has been proposed to test how tools handle them (12). With the patient configuration file, our method can create these cases. Synthetic records have also been proposed for educational use (11). Our records may also be useful in medical education.

### Further development and validation

Our method could be improved in four ways. First, several criteria in the LLM-based assessment failed because the records did not fully follow the NHG guidelines. Deviations from guidelines can be realistic, as discussed above. Unintended deviations could be reduced by giving the model the relevant guideline during generation. In a previous study, providing the guideline increased the accuracy of LLM answers about that guideline from 43% to 67% (38). The repair round could also be improved. It resolved many errors but also introduced new ones. In our study, the model received feedback only on failed criteria. Specifying which parts of a note are correct could prevent new errors during repair. This approach has been used in a previous pipeline (22). In addition, a different model could be used for the assessment.

Second, the records could become more realistic. In previous studies, synthetic data were more orderly than real data (11,21,39). While documentation noise was added, the structure of the records was more orderly than real-world data. They contained fewer contacts and episodes than expected from national data (Table 3). To improve this, the generation of the records could be based on real-world data. Previous studies based allergies or the distribution of conditions on national data, rather than leaving these to the model (12,14). Similarly, the number of contacts and episodes could be based on age-specific national data. A further step is to run the pipeline within the secure environment of the Rijnmond Gezond database. Real notes could then serve as examples in the prompt, as was done for Dutch physiotherapy records and Dutch medical dialogues (13,39). The frequency of documentation noise could also be measured in real notes. A caveat is that LLMs can reproduce personally identifiable information from their input in their output (40). The synthetic records should therefore be checked for fragments of real notes before they leave the secure environment. The records should be newly generated rather than copied from real notes.

Third, the evaluation could be extended with the methods from previous studies (12,14,21–24). We used LLM-based validators and a limited review by one physician. We compared the records with population statistics only for the number of contacts and episodes.

Several general practitioners could compare synthetic and real records in a blinded design (23). They could additionally review the criteria of the LLM-based assessment to identify missing criteria. The comparison with population statistics could be extended with quality indicators of care (24). For Dutch general practice, NHG quality indicators for chronic care could be used (41). The results could be compared with national benchmark data (42). This requires a larger number of records than in our study.

Fourth, our benchmark could be extended with the types of questions that were more difficult for LLMs in previous benchmarks. Examples are questions that require information from multiple notes or questions about information that is absent from the record (27,28). The questions could also be written and scored by independent raters.

### Strengths and limitations

This study had several strengths. To our knowledge, it is the first study to generate synthetic longitudinal records of Dutch general practice. The records covered 6 to 20 years of care. They combined free-text notes and letters with structured data. No real patient data were entered into the model, so the records can be shared openly. The method is customizable. Patient characteristics, episodes and the amount of documentation noise can be set in patient configuration files. The code and records are openly available. Quality was assessed at three levels: technical checks, an LLM-based assessment and a face validity review. Finally, the records were tested in their intended use, as test data in a question answering benchmark.

This study also had limitations. First, the pipeline comparison and the face validity review were limited. The two pipelines were compared on a single pilot record each. Face validity was assessed by one general practitioner in training. To reduce bias, the review was blinded. The ten final records were not reviewed by a general practitioner. All final records were assessed with the technical checks and the LLM-based assessment.

Second, the quality assessment may have overestimated the quality of the records. The same LLM was used for generation, assessment and repair. LLMs have been shown to rate their own output higher than output from other LLMs or humans (43). To reduce this risk, the technical checks were performed without an LLM. For guideline-based criteria, the model had to base its assessment on the NHG guidelines. In addition, 165 of the 570 technical checks were reported as missing (Table 4). This category included criteria that did not apply to the record, for example because it contained no microbiology results. It also included criteria that could not be assessed with the available record fields. These two situations were not distinguished. Errors in content that could not be assessed may have gone undetected. The LLM-based assessment covered part of this content.

Third, the final records still contained errors. Only one automated repair round was performed, without web search of the NHG guidelines, to limit costs. Criteria that still failed after this round were accepted, as was one failed technical criterion. All changes were logged and are available, so the remaining errors are transparent to users of the records.

Fourth, the records contained fewer patient contacts than expected from national data. We set the number of contacts to about five per year. This allowed record length to be controlled, which is relevant because record length affects LLM performance (28). In practice, the number of contacts increases with age (18). A fixed number per year therefore overestimated the number of contacts in younger patients and underestimated it in older patients.

Finally, the benchmark questions and reference answers were written by the author, who also scored the answers. This may have introduced bias in the selection and scoring of questions. To limit this, reference answers were defined before the questions were given to the model. Most questions concerned a single fact in a single note, so the high score may overestimate performance on more complex tasks.

### Conclusion

We developed a customizable method to generate synthetic longitudinal Dutch general practice records with an LLM. Our question answering benchmark showed that the records could be used as test data, although they were more orderly than real records and still contained some errors. With further development, the method and the records can support the development and testing of LLM applications for general practice.

## Data availability

The code, patient configurations, assessment results, benchmark questions and the ten final records are publicly available at https://github.com/viviannguyen24/synthetic-gp-records. The supplementary files are available with the online version of this preprint. Further information is available from the corresponding author on request.

