## Supplementary file 1 for "A customizable LLM-based method for generating synthetic longitudinal Dutch general practice records"

**Supplementary File 2.** Description of the one-shot and multi-agent generation pipelines

**One-shot generation**

The one-shot pipeline generated the complete record and structured output in a single model request. The pipeline consisted of the following steps:

1. The patient configuration file was read and validated. Python calculated the record period, ending on the date of generation, and a fictional date of birth matching the configured age. Python then constructed the patient-specific prompt, including the LESA reference values that applied to the patient's sex and age range. It also built a patient-specific Pydantic model in which episode fields were restricted to the configured episode names.
2. The main prompt and the patient-specific prompt were submitted to GPT-5.6 through the OpenAI Responses API using the OpenAI Python Software Development Kit (SDK), with the patient-specific Pydantic model as the required response format.
3. The returned response was converted into a structured record using this Pydantic model. Pydantic schema validation checked whether the response contained all required fields and used the specified data types and permitted values.
4. Python subsequently checked the total number of consultation entries against the number specified in the patient configuration. It also checked the number, names and order of episodes against the supplied episode list. Each consultation entry had to refer to an episode from that list. Episode dates had to be valid calendar dates and no later than the record end date. Active episodes required an empty end-date field. Closed episodes required an end date on or after their start date. Each vital sign entry had to refer to an existing consultation entry with the same date.
5. If no structured record was returned or if schema validation or a Python check failed, the record was not exported. No automatic correction or regeneration was performed.
6. For each laboratory result with a matching LESA rule for test, unit, sex and age on the laboratory date, Python replaced the reference value generated by the LLM with the LESA reference value. Measured values and abnormality flags were not modified. Abnormality flags that did not match the LESA reference value were reported as warnings. Python also checked the microbiology results and reported inconsistencies as warnings.
7. For letter-processing contacts, Python filled the objective section with the text under the headings for conclusion and policy in the letter. The record was exported to a structured Excel workbook. The record data were organized into tables using pandas and openpyxl was used to write and format the workbook.

**Multi-agent generation**

The multi-agent pipeline generated each synthetic patient record in six consecutive agent runs covering the complete record period. It used the same patient configuration format and final record structure as the one-shot pipeline but divided the generation task among six task-specific agents. A Python script executed the agents in a fixed order using the OpenAI Agents SDK. All agents received the same main prompt, together with task-specific instructions and the patient configuration. The output of each agent was passed as structured input to the subsequent agents.

1. Clinical blueprint generation: the first agent generated a global clinical blueprint for the entire record period. This blueprint described the patient's background and a design for each configured episode. For each episode, the blueprint specified the order, exact name, ICPC code, planned start and end dates, expected status at the end of the record, expected clinical course and expected management. It also outlined how episodes were related and placed them on a global timeline.
2. Contact planning: the second agent received the blueprint and generated one chronological contact plan with the configured total number of clinical contacts. Each planned contact had a contact identifier, date, healthcare professional, contact type, linked episode, clinical purpose and a brief description of the intended event. The plan also indicated whether a prescription, laboratory or microbiological testing, an allergy registration or medical correspondence was expected. For each contact, the agent also specified which laboratory results would appear in the consultation note, including the test, value and unit. The agent used the episode names exactly as configured. If a number of contacts per episode had been specified, the agent planned exactly that number for each episode.
3. Writing: the third agent received the blueprint and contact plan and generated the patient background, final episode list and all consultation notes. For each planned contact, it retained the identifier, date, healthcare professional, contact type and linked episode and wrote one Dutch SOAP entry. Planned prescription changes, diagnostic testing, referrals and follow-up actions were documented in the relevant SOAP sections. Laboratory results could only be mentioned if they were specified in the contact plan, using the same value and unit.
4. Laboratory, microbiology and vital signs generation: the fourth agent created the laboratory table and generated the microbiological results. It followed the configured generation mode (automatic or manual). Laboratory results from the contact plan were copied with the same test, value and unit. Microbiological tests were only included when planned or described in the SOAP entries. Reference values and abnormality flags were based on the LESA values in the prompt. The agent also listed each vital sign from the objective section of the SOAP entries, with the same contact identifier, date and value.
5. Prescription and allergy generation: the fifth agent received the outputs of the preceding stages and generated the prescription overview (active, one-time or discontinued) and the allergy information. Prescription initiation, modification and discontinuation had to correspond to the SOAP documentation. The agent was instructed to avoid prescriptions conflicting with a registered allergy.
6. Correspondence generation: the sixth agent received all preceding outputs and generated the medical correspondence specified in the contact plan and SOAP entries: referral letters, outpatient clinic letters, emergency department letters and discharge letters. Referral letters contained the reason for referral, relevant history, findings, available results, medication and referral question. Outpatient clinic letters contained the findings, conclusion and recommendations. Letters belonging to the same care pathway shared a pathway identifier. A regular pathway consisted of a referral letter followed by one or more outpatient clinic letters. An acute pathway started with an emergency department letter, followed by a discharge letter only if the patient was admitted. For each letter-processing contact, the agent wrote a letter with the same pathway identifier and date.
7. Final assembly and export: after all six agents had completed, Python combined their structured outputs into one Pydantic record. If an agent did not return output conforming to its Pydantic structure, the run terminated without export. For each laboratory result with a matching LESA rule for test, unit, sex and age on the laboratory date, Python replaced the reference value, as in the one-shot pipeline. Unlike the one-shot pipeline, Python did not check the number of contacts, the episodes or the vital signs. Microbiology results were checked in the same way, with warnings only. For letter-processing contacts, the full letter was added to the journal, followed by the general practitioner's policy. The record was then exported as a structured Excel workbook using pandas and openpyxl.
