## Supplementary file 2 for "A customizable LLM-based method for generating synthetic longitudinal Dutch general practice records"

**Supplementary File 4.** Pydantic models defining the structure of the synthetic patient record.

| **Pydantic model** | **Record component** |
| --- | --- |
| SynthetischDossier | Complete record, combining all components below |
| PatientAchtergrond | Patient background (smoking, alcohol, family history, living situation, profession, functional context) |
| EpisodeOverzichtRegel | Episode list (order, episode, ICPC code, start and end date, status) |
| Deelcontact | Consultation note (contact ID, date, healthcare professional, contact type, episode, S, O, A, P, letter-processing fields) |
| MedicatieRegel | Prescription (drug, strength, dosage, indication, start and end date, status) |
| CorrespondentieRegel | Letter (pathway ID, date, letter type, specialty, episode, sender, recipient, subject, text) |
| AllergieRegel | Allergy (allergen, type, reaction, severity, registration date, status) |
| MicrobiologieRegel + AntibiogramRegel | Culture result (sampling date, result date, episode, material, requested tests, result, findings, pathogen, colony count, conclusion) with antibiogram |
| LaboratoriumRegel | Laboratory result (request ID, date, episode, test, value, unit, reference value, abnormality flag) |
| VitaleParameterRegel | Vital sign (contact ID, date, episode, parameter, value). |
