## Supplementary file 3 for "A customizable LLM-based method for generating synthetic longitudinal Dutch general practice records"

**Table 4.** Documentation noise and tokens in the ten final records

|  | **P01** | **P02** | **P03** | **P04** | **P05** | **P06** | **P07** | **P08** | **P09** | **P10** | **Total** |
| --- | --- | --- | --- | --- | --- | --- | --- | --- | --- | --- | --- |
| **Sections eligible for noise** | 125 | 264 | 370 | 178 | 208 | 328 | 141 | 230 | 151 | 296 | 2291 |
| **Sections with noise drawn** | 104 | 229 | 328 | 155 | 181 | 285 | 119 | 200 | 129 | 259 | 1989 |
| Abbreviations | 98 | 217 | 301 | 146 | 170 | 268 | 114 | 191 | 123 | 244 | 1872 |
| Spelling errors | 23 | 55 | 81 | 36 | 45 | 68 | 27 | 47 | 27 | 63 | 472 |
| Punctuation errors | 19 | 53 | 72 | 34 | 39 | 59 | 24 | 45 | 27 | 56 | 428 |
| Clinical shorthand | 16 | 49 | 61 | 22 | 32 | 51 | 20 | 50 | 20 | 42 | 363 |
| **Tokens** | 10192 | 24601 | 23568 | 18522 | 20600 | 23224 | 13441 | 17083 | 18034 | 30985 | 200250 |
